# Age-Related Trajectories of Development in Angelman Syndrome as Assessed by the Bayley Scales of Infant and Toddler Development, Fourth Edition

**DOI:** 10.64898/2026.12.17.26370806

**Authors:** Sarah Nelson Potter, Julia Ann Zhang, Batsheva Friedman, Julia Gable, Nadia Ali, Ayala Ben-Tall, Cyrus Boelman, Kelly E. Caravella, Zumin Chen, Margaret DeRamus, Dea Garic, Anne Hoffmann, Catherine T. Lowe, Katherine C. Okoniewski, Megan Robbins, Jane Summers, Sarika U. Peters, Robert W. Komorowski, Mark D. Shen, Lynne M. Bird, Wen-Hann Tan, Anne C. Wheeler, Anjali Sadhwani

## Abstract

**Purpose:** This study characterized age-related trajectories of cognitive, communication, and motor functioning in individuals with Angelman syndrome (AS) using the Bayley Scales of Infant and Toddler Development, Fourth Edition (Bayley-4), and examined differences by molecular subtype and associations with adaptive functioning.

**Methods:** A total of 235 individuals (104 females, 44%) with AS (ages 6 months to 56.7 years) completed one to five Bayley-4 assessments, including 139 with a deletion subtype and 96 with a non-deletion subtype. Growth scale values (GSVs) for the Cognitive, Receptive Communication, Expressive Communication, Fine Motor, and Gross Motor scales were analyzed using linear mixed-effects models with log_2_-transformed age; raw-score and converted Bayley-III sensitivity analyses were also conducted. Baseline Bayley-4 and Vineland-3 GSVs were examined using age-adjusted partial correlations.

**Results:** Scores increased nonlinearly with age on all scales, with faster gains early in life that slowed over time. Participants with non-deletion subtypes scored significantly higher at age 15 on all scales and showed steeper age-related increases on all scales but Gross Motor. Sensitivity analyses showed similar patterns. Bayley-4 and Vineland-3 scores were positively correlated in both groups, most strongly for motor outcomes.

**Conclusion:** Bayley-4 scores indicate continued but nonlinear skill acquisition across the observed age range in individuals with AS, with developmental level and most trajectories differing by deletion status. These findings provide Bayley-4-specific natural history benchmarks and support complementary use of direct assessment and caregiver report in clinical trial planning.

---

Angelman syndrome (AS) is a rare neurogenetic condition caused by deficient expression or function of the maternally inherited *UBE3A* allele in the brain. The core phenotype includes severe to profound intellectual disability, speech impairment, gait ataxia and/or tremulousness, and a characteristic behavioral profile; seizures and microcephaly are also common (Dagli et al., 1993). AS results from a maternal deletion of chromosome 15q11-q13 (affecting ∼65-70% of individuals), paternal uniparental disomy (UPD; ∼5-10%), an imprinting defect (ImpD; ∼5-10%), or a pathogenic variant in *UBE3A* (∼10-15%). The latter three mechanisms are frequently grouped as non-deletion subtypes because the other critical genes in the chromosomal region remain functional.

Molecular etiology is an important source of phenotypic variability in AS. Early genotype-phenotype studies identified deletion AS as the most severely affected molecular class across multiple clinical characteristics (Lossie et al., 2001). More recent analyses have likewise documented differences in developmental, neurologic, behavioral, and medical outcomes, with individuals with deletions generally demonstrating greater impairment than those with non-deletion forms of AS (Gwaltney et al., 2024; Keute et al., 2021; Potter et al., 2026; Sadhwani et al., 2023; Yang et al., 2021). These differences are clinically relevant because they may influence baseline functioning, the rate and timing of skill acquisition, and the interpretation of developmental change in observational studies and clinical trials.

Developmental functioning is a particularly important outcome in AS because limitations in cognition, communication, and motor skills affect participation and independence throughout life. Cross-sectional descriptions are useful for characterizing the developmental profile, but longitudinal data are needed to describe how skills change with age and whether the rate of change differs by molecular subtype. Caregiver-reported milestone data indicate that individuals with AS continue to acquire developmental and daily living skills over an extended period, although the probability and timing of skill attainment vary by molecular subtype. Individuals without a deletion are more likely to attain many milestones and daily living skills and often do so earlier than individuals with a deletion (Sadhwani et al., 2024).

The Bayley Scales of Infant and Toddler Development has been used extensively to characterize cognitive, communication, and motor functioning in AS, including among individuals whose chronological ages exceed the normative age range of the measure. A longitudinal study of 236 children with AS assessed with the Bayley Scales of Infant and Toddler Development, Third Edition (Bayley-III; Bayley, 2006) found continued developmental gains through at least 12 years of age. Children with deletions had lower scores and slower skill acquisition than children with *UBE3A* pathogenic variants. Participants with UPD and ImpD showed similar developmental profiles that were generally intermediate between the deletion and *UBE3A* pathogenic variant groups (Sadhwani et al., 2023). These findings established important natural history benchmarks, but they were based on a previous edition of the instrument.

The Bayley Scales of Infant and Toddler Development, Fourth Edition (Bayley-4; Bayley & Alyward, 2019) revised item content, administration procedures, and scoring, including the introduction of partial credit and structured caregiver questions for selected items. Although GSVs were available for the Bayley-III, Bayley-4 GSVs reflect edition-specific item content, scoring, and calibration (Daniel, 2023). Incorporating caregiver information on selected items may help capture skills that are not readily demonstrated during a structured assessment, which may be particularly relevant to expressive communication in AS. These changes warrant evaluation of developmental trajectories using the current edition rather than assuming that Bayley-III estimates apply directly. Recent work examining Bayley-III measurement in AS reported generally good scalability for most scales but weaker performance for Expressive Communication and instability in some item-level scores across repeated assessments (ten Hooven-Radstaake et al., 2025). Together, these findings underscore the importance of evaluating how the current edition performs longitudinally in this population and of interpreting domain-specific results rather than relying only on a global characterization of development.

Score selection is also consequential when developmental change is the primary outcome. Standard scores describe performance relative to age-based norms and are applicable only within the measure’s normative age range; within that range, they may remain at the floor even when absolute skills increase, especially in populations with profound intellectual and developmental disabilities. Age-equivalent scores provide a clinically interpretable description of developmental level, but multiple raw scores may correspond to the same age equivalent, which can obscure smaller changes. Raw scores preserve observed performance but are not designed as equal-interval measures. GSVs are Rasch-derived estimates of absolute performance intended to support evaluation of change within the same subtest over time (Daniel, 2023; Daniel & Vannier, 2022). An absolute-performance metric is particularly relevant in AS, where acquisition of early developmental skills may continue well beyond the measure’s normative age range and may not be adequately represented by age-normed scores. Because Bayley-4 subtests have separate calibrations, GSV magnitudes should be interpreted within a scale rather than compared across scales. Recent methodological work similarly emphasizes matching the score type to the analytic objective when evaluating change in neurodevelopmental conditions (Farmer et al., 2025; Farmer et al., 2023).

Developmental assessment and caregiver-reported adaptive behavior provide complementary perspectives on functioning. The Bayley-4 evaluates developmental skills through standardized clinician-administered tasks and caregiver responses to selected items, whereas the Vineland Adaptive Behavior Scales, Third Edition (Vineland-3; Sparrow et al., 2016), assesses typical adaptive functioning in everyday contexts through a caregiver interview. Prior research in AS using the Vineland Adaptive Behavior Scales, 2^nd^ edition (Vineland-II; Sparrow et al., 2005) and Vineland-3 have documented substantial impairments in adaptive functioning, a relative weakness in expressive communication, continued growth over time, and higher functioning among participants with non-deletion subtypes (Gwaltney et al., 2024). Examining associations between Bayley-4 and Vineland-3 scores can clarify how developmental performance relates to everyday adaptive functioning, while recognizing that the measures differ in content and assessment approach but are not wholly independent in their use of caregiver information.

Building on prior Bayley-III natural history findings, this study provides Bayley-4-specific estimates across a broader chronological age range and examines associations with caregiver-reported adaptive functioning. Sensitivity analyses incorporating publisher-converted Bayley-III GSVs additionally evaluate whether the overall pattern of findings is maintained when observations from both editions are included, informing interpretation of longitudinal datasets that span an edition transition.

The current study sought to: (1) characterize longitudinal trajectories of cognitive, receptive communication, expressive communication, fine motor, and gross motor functioning using Bayley-4 GSVs; (2) evaluate differences in developmental functioning and rates of age-related change between deletion and non-deletion molecular subtypes; and (3) examine associations between baseline Bayley-4 domains and Vineland-3 communication and motor scores.

## Methods

### Participants

The sample consisted of 235 individuals with a molecular diagnosis of AS confirmed through review of clinical diagnostic reports. Between 2020 and 2026, data were collected longitudinally (approximately annually) at the University of North Carolina (UNC) at Chapel Hill (P50 HD103573-8084) or as part of the Angelman Syndrome Natural History Study (ClinicalTrials.gov identifier: NCT04507997). Participants in the current study may also have contributed data to previous NHS studies of Bayley-III developmental functioning (Sadhwani et al., 2023) and Vineland-3 adaptive functioning (Potter et al., 2026); thus, the samples may overlap.

The data for the current study were collected at 10 sites: Alberta Children’s Hospital, Boston Children’s Hospital, BC Children’s Hospital, UNC Carolina Institute for Neurodevelopmental Disabilities, Children’s Hospital Colorado, Children’s Hospital of Eastern Ontario, Emory University Advanced Center for Genetic Therapies, Rady Children’s Hospital San Diego, Rush University Medical Center, and Vanderbilt University Medical Center. Bayley assessments and Vineland interviews with a primary caregiver were conducted or supervised by a licensed psychologist with expertise in AS. Participants were excluded from analyses if they were known to have mosaicism. Participants between the ages of 6 months and 56 years were included in analyses.

### Measures

#### Bayley Scales of Infant and Toddler Development, Fourth Edition

The Bayley-4 is a standardized, clinician-administered assessment of early developmental functioning. The current study examined five scales: Cognitive, Receptive Communication, Expressive Communication, Fine Motor, and Gross Motor. These scales provide complementary information about problem solving and early cognitive skills, understanding and production of communication, and fine and gross motor performance. Caregiver responses were incorporated for selected Bayley-4 items in accordance with standardized administration and scoring guidance. In AS research, the Bayley is often administered well beyond its normative age range (16 days to 42 months) because many older individuals with AS do not progress developmentally past the skill level it assesses. Accordingly, interpretation in this study focused on absolute-performance metrics rather than age-normed standard scores.

Not all Bayley-4 scales were administered at every assessment. Depending on performance on selected Cognitive items, some participants completed other cognitive and language measures (the Leiter International Performance Scale, 3^rd^ Edition [Roid & Koch, 2017] and/or Preschool Language Scales [Zimmerman et al., 2011]) instead of the Bayley-4 Cognitive and communication scales; the motor scales were administered regardless of performance on the Cognitive items. Sample sizes therefore differ across scales.

Three score types from the Bayley-4 were used: age-equivalent, growth scale values (GSVs), and raw scores were summarized at baseline; GSVs served as the primary longitudinal outcomes, and raw scores were used in sensitivity analyses. GSVs are approximately equal-interval measures of absolute ability calibrated separately for each subtest and therefore should not be compared or averaged across subtests.

#### Vineland Adaptive Behavior Scales, Third Edition

The Vineland-3 Comprehensive Interview Form assesses adaptive functioning through an interview with a primary caregiver. Vineland-3 GSVs were used in the present analyses. Analyses focused on Receptive Communication, Expressive Communication, Fine Motor, and Gross Motor because these Vineland-3 subdomains correspond to the Bayley-4 communication and motor scales. The Bayley-4 and Vineland-3 differ in method and context: the Bayley-4 assesses developmental performance through structured tasks and permits caregiver responses to selected items, whereas the Vineland-3 assesses caregiver-reported typical functioning in everyday contexts.

### Data Analysis Plan

#### Descriptive Analyses

Baseline was defined as the first available Bayley-4 assessment for each participant. Baseline participant characteristics and Bayley-4 age-equivalent, GSV, and raw scores were summarized overall and by deletion status. Categorical variables were summarized using frequencies and percentages and compared between deletion groups using Pearson chi-squared tests or Fisher’s exact tests when cell counts were less than five. Continuous variables were summarized using the number of available observations, means, standard deviations, and ranges and compared between deletion groups using Wilcoxon rank-sum tests. Baseline Bayley-4 scores were compared using Wilcoxon rank-sum tests. Bayley-4 age-equivalent values above the reported upper limit of 41 months, 8 days were treated as 42 months for descriptive analyses.

#### Model Selection

Because the functional form of age needed to be determined before the primary models could be specified, candidate specifications were compared using Receptive Communication GSVs as a representative outcome. Candidates included linear, quadratic, logarithmic, and spline age terms, as well as a log-transformed outcome. Candidate models were estimated using maximum likelihood and compared using the Akaike information criterion (AIC), Bayesian information criterion (BIC), and marginal *R*^2^, along with parsimony and interpretability (**Supplemental Table S1**). Although the spline specification showed the best statistical fit, its parameters are less readily interpretable. The log_2_(age) specification fit substantially better than a linear term, performed comparably to a quadratic term, captured the expected pattern of faster growth at younger ages followed by slower growth, and provided a parsimonious form that could be applied across domains, with age associations expressed per doubling of age. This specification was therefore selected for the primary analyses, which were estimated using restricted maximum likelihood.

#### Primary Longitudinal Models

Separate linear mixed-effects models were fitted for the Cognitive, Receptive Communication, Expressive Communication, Fine Motor, and Gross Motor domains using the selected log_2_(age) specification. Each model included a random participant intercept to account for correlation among repeated observations from the same participant. Fixed effects included age, deletion status, and the interaction between age and deletion status. Deletion served as the reference group. Age was centered at 15 years (the mean age across all observations in the deletion group). Consequently, the intercept represents the predicted score for the deletion group at age 15; the age coefficient represents the average change associated with a doubling of age in the deletion group; the non-deletion coefficient represents the predicted difference between groups at age 15; and the interaction represents the difference between groups in the age-associated change. Models used all available observations for each participant and yield valid estimates when missingness is unrelated to unobserved outcomes after accounting for the model covariates (i.e., missing at random). The numbers of participants and observations contributing to each model are summarized in the Results and reported by molecular subtype and age in the supplemental material.

#### Raw-Score Sensitivity Analysis

Equivalent mixed-effects models using Bayley-4 raw scores were fitted as sensitivity analyses. Concordance between the GSV and raw-score findings was evaluated by comparing the direction and statistical significance of age, deletion-status, and age-by-deletion-status effects.

#### Bayley-III Conversion Sensitivity Analysis

As a secondary sensitivity analysis, available Bayley-III GSVs were converted to the corresponding Bayley-4 GSV metric using a conversion table provided by the test publisher (i.e., Pearson). The primary mixed-effects models were then repeated using the combined observed Bayley-4 and converted Bayley-III GSV data. Five Bayley-III Expressive Communication GSVs were at the lower limit of the conversion table and could not be converted; these observations were excluded from the expanded-sample Expressive Communication model. Because incorporating converted scores changed both the score source and the number of participants and observations available for analysis, these models were used to evaluate the robustness of the overall pattern rather than for direct coefficient-by-coefficient comparison with the primary Bayley-4-only models.

#### Bayley-4 and Vineland-3 Correlations

Finally, Pearson partial correlations controlling for chronological age in years at the Bayley-4 assessment were calculated among baseline Bayley-4 GSVs and the GSVs from the corresponding Vineland-3 assessment, separately for deletion and non-deletion participants. Age was controlled because skills measured by both instruments increase with age, which could otherwise inflate associations. Each participant’s earliest qualifying pair of assessments was used, and analyses were restricted to Bayley-4 and Vineland-3 assessments completed within 8 weeks of each other. Pairwise complete observations were used. The correlation matrices include within-measure as well as cross-measure associations to provide context for the magnitude of corresponding Bayley-4/Vineland-3 relationships. All *p-*values were two-sided, and statistical significance was defined as *p* < .05. *P*-values for baseline group comparisons were Bonferroni-adjusted for multiple comparisons. No adjustment was applied to the mixed-effects models or partial correlations. Analyses were performed using R (version 4.6.1, R Core Team 2023) and Stata (version 19).

## Results

### Sample Characteristics

The sample included 235 participants, of whom 139 (59%) had a deletion subtype and 96 (41%) had a non-deletion subtype. Among those with a non-deletion subtype, 51 (22% of the full sample) had a *UBE3A* mutation and 45 (19%) had UPD or ImpD. The sample included 131 males (56%) and 104 females (44%). Mean age at the baseline visit was 13.0 years (SD = 11.3), with a median of 9.7 years and a range from 6 months to 56.7 years. Participant visits ranged from one to five, with an average of 1.8 visits per participant (*SD* = 0.9). Overall, 113 participants (48.1%) completed one assessment and 122 (51.9%) completed two or more assessments; the distribution by deletion status is presented in Supplemental Table S2. Of the 420 observations, 132 (31.4%) were collected at ages 18 years or older. Distributions of participants and observations by age band and molecular subtype are presented in Supplemental Tables S3 and S4, respectively. Additional participant characteristics are summarized in **Table 1**. **Baseline Bayley-4 Scores**

**Table 1.** Participant Characteristics.

| **Variable** | **Deletion (*n* = 139)** | **Non-deletion (*n* = 96)** | **Overall (*N* = 235)** |
|---|---|---|---|
| **Sex, *n* (%)** |  |  |  |
| Male | 73 (53%) | 58 (60%) | 131 (56%) |
| Female | 66 (47%) | 38 (40%) | 104 (44%) |
| **Race, *n* (%)** |  |  |  |
| White | 100 (71%) | 81 (84%) | 181 (77%) |
| Black | 6 (4%) | 3 (3%) | 9 (3%) |
| Asian | 13 (9%) | 1 (1%) | 14 (5%) |
| Other | 2 (1%) | 2 (2%) | 4 (1%) |
| Multiracial | 14 (10%) | 8 (8%) | 22 (9%) |
| Unknown | 4 (2%) | 1 (1%) | 5 (2%) |
| **Ethnicity (Hispanic/Latino), *n* (%)** |  |  |  |
| Yes | 27 (19%) | 10 (10%) | 37 (15%) |
| No | 107 (76%) | 83 (86%) | 190 (80%) |
| Unknown | 5 (3%) | 3 (3%) | 8 (3%) |
| **Age at Baseline (Years)** |  |  |  |
| Mean (*SD*) | 13.3 (12.0) | 12.7 (10.3) | 13.0 (11.3) |
| Range | 0.5-56.7 | 0.8-50.5 | 0.5-56.7 |
| **Age at Last Visit (Years)** |  |  |  |
| Mean (*SD*) | 14.4 (12.4) | 13.9 (10.2) | 14.2 (11.5) |
| Range | 0.5-56.7 | 1.0-50.5 | 0.5-56.7 |
| **Number of Visits** |  |  |  |
| Mean (*SD*) | 1.7 (0.9) | 1.9 (1.0) | 1.8 (0.9) |
| Range | 1-4 | 1-5 | 1-5 |

*Note*. Continuous variables were evaluated using Wilcoxon rank-sum tests; sex using a chi-square test; and race and ethnicity using Fisher’s exact tests because expected cell counts were <5. P-values were Bonferroni-adjusted for six comparisons; none were statistically significant.

**Table 2** presents baseline Bayley-4 age-equivalent, GSV, and raw-score distributions by deletion status. Across all five scales and all three score types, mean scores were higher in the non-deletion group than in the deletion group.

**Table 2.** Baseline Bayley-4 Scores by Deletion Status.

|  |  | **Mean (*SD*)<br>[Range]** |  |  |
| **Score type** | **Domain** | **Deletion<br>(*n* = 139)** | **Non-deletion<br>(*n* = 96)** | **Overall<br>(*N* = 235)** |
|---|---|---|---|---|
| Age equivalent (months) | Cognitive | 12.2 (4.8)<br>[4–28] | 20.7 (7.2)<br>[8–42]‡ | 15.2 (7.0)<br>[4–42]‡ |
|  | Receptive | 11.4 (5.3)<br>[3–32] | 20.6 (8.9)<br>[5–42]‡ | 14.6 (8.1)<br>[3–42]‡ |
|  | Expressive | 7.4 (2.9)<br>[1–17] | 11.5 (6.2)<br>[4–42]‡ | 8.8 (4.7)<br>[1–42]‡ |
|  | Fine motor | 12.5 (5.6)<br>[4–33] | 25.5 (10.2)<br>[8–42]‡ | 17.8 (10.1)<br>[4–42]‡ |
|  | Gross motor | 12.8 (3.9)<br>[4–26] | 19.8 (8.0)<br>[7–42]‡ | 15.7 (6.8)<br>[4–42]‡ |
| Growth scale value | Cognitive | 499.4 (10.2)<br>[476–524] | 514.2 (10.6)<br>[490–543] | 504.6 (12.5)<br>[476–543] |
|  | Receptive | 494.5 (10.7)<br>[472–533] | 512.2 (16.2)<br>[483–556] | 500.7 (15.4)<br>[472–556] |
|  | Expressive | 485.5 (7.0)<br>[466–509] | 494.9 (12.3)<br>[479–550] | 488.7 (10.2)<br>[466–550] |
|  | Fine motor | 501.5 (9.9)<br>[470–529] | 520.3 (14.2)<br>[492–556] | 509.1 (15.0)<br>[470–556] |
|  | Gross motor | 503.3 (11.0)<br>[476–524] | 515.9 (11.1)<br>[483–546] | 508.4 (12.7)<br>[476–546] |
| Raw score | Cognitive | 65.6 (18.0)<br>[30–116] | 94.6 (22.0)<br>[50–152] | 75.7 (23.9)<br>[30–152] |
|  | Receptive | 30.1 (7.9)<br>[16–66] | 45.1 (15.0)<br>[23–83] | 35.3 (13.0)<br>[16–83] |
|  | Expressive | 15.1 (4.7)<br>[6–34] | 22.5 (11.4)<br>[11–74] | 17.7 (8.5)<br>[6–74] |
|  | Fine motor | 41.5 (9.3)<br>[15–69] | 60.1 (14.0)<br>[33–91] | 49.1 (14.6)<br>[15–91] |
|  | Gross motor | 68.7 (13.7)<br>[27–96] | 84.1 (13.9)<br>[41–116] | 75.0 (15.7)<br>[27–116] |

*Note.* Wilcoxon rank sum tests indicated significant differences across all subdomains (Bonferroni-adjusted *p*s < .001), with the deletion group showing consistently lower scores on average compared with the non-deletion group. Available sample sizes for the deletion, non-deletion, and overall groups, respectively, were: Cognitive, 139/75/214; Receptive Communication, 137/73/210; Expressive Communication, 138/73/211; Fine Motor, 138/95/233; and Gross Motor, 135/92/227. Age-equivalent scores are reported in months; growth scale values and raw scores are reported in scale units. Age-equivalent values above 41 months, 8 days (i.e., the highest possible score) were treated as 42 months. Fifteen values reached this ceiling, all in the non-deletion group: Cognitive (2), Receptive Communication (3), Expressive Communication (1), Fine Motor (6), and Gross Motor (3). ‡ Range includes one or more ceiling values.

For age-equivalent scores, the largest mean subtype difference was observed for Fine Motor, for which the deletion and non-deletion means were 12.5 and 25.5 months, respectively. Expressive Communication had the lowest mean age-equivalent scores in both subtype groups (7.4 and 11.5 months in the deletion and non-deletion groups, respectively). Means for the remaining scales are shown in **Table 2**.

GSV and raw-score distributions showed the same general pattern of higher baseline scores in the non-deletion group. Fifteen age-equivalent values reached the scoring ceiling and were assigned a value of 42 months for analysis. All ceiling observations occurred in the non-deletion group and were distributed across Cognitive (2), Receptive Communication (3), Expressive Communication (1), Fine Motor (6), and Gross Motor (3).

### Primary Bayley-4 GSV Models

**Table 3** presents the mixed-effects model estimates for Bayley-4 GSVs, and **Figures 1–5** display the fitted trajectories by age and deletion status for Cognitive, Receptive Communication, Expressive Communication, Fine Motor, and Gross Motor GSVs, respectively. Age coefficients were positive for all five GSV outcomes (all *p*s < .001). Because age was log_2_-transformed, each coefficient represents the estimated increase in GSV associated with a doubling of age.

**Figure 1.**
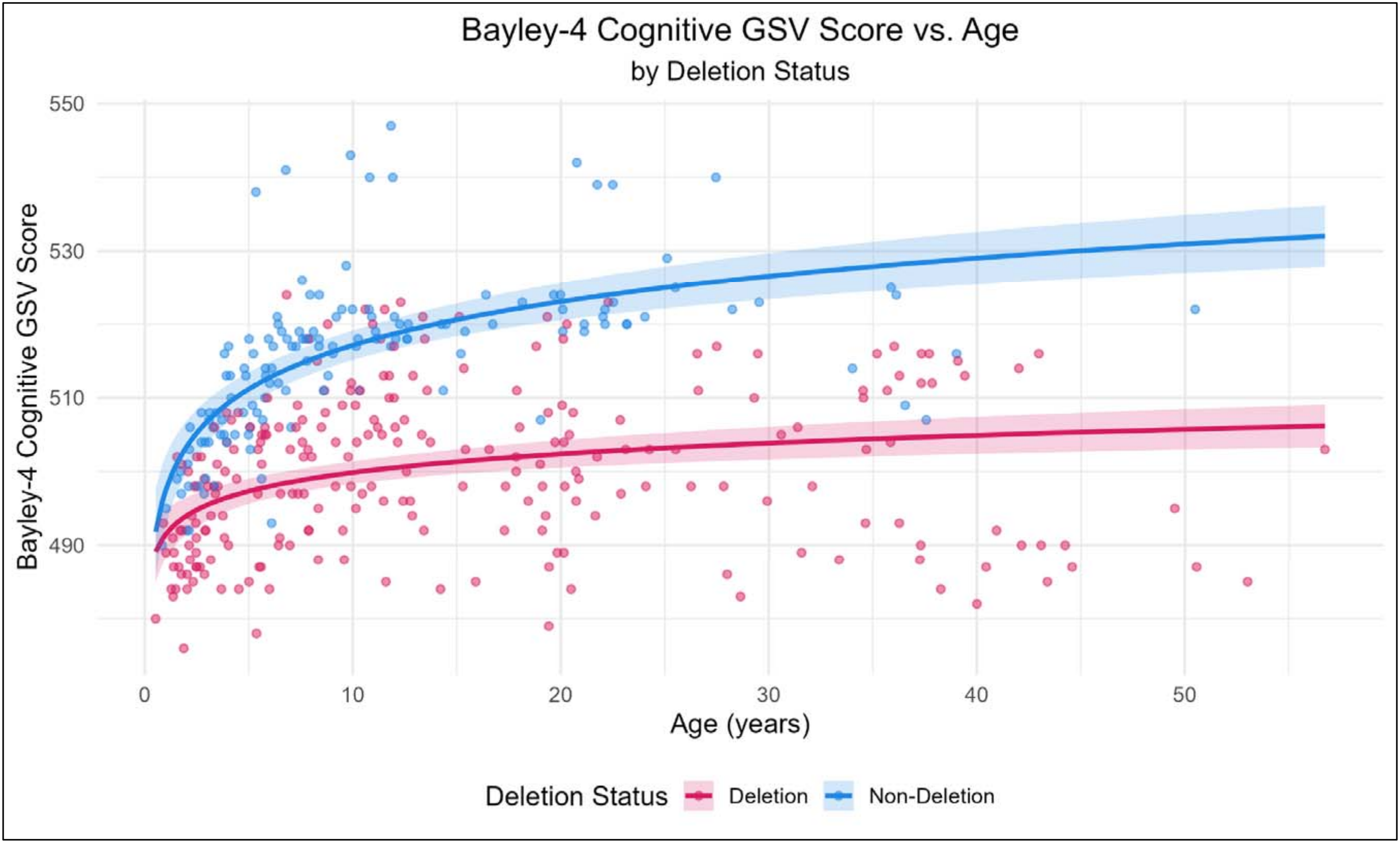
Bayley-4 Cognitive Growth Scale Values by Age and Deletion Status

**Figure 2.**
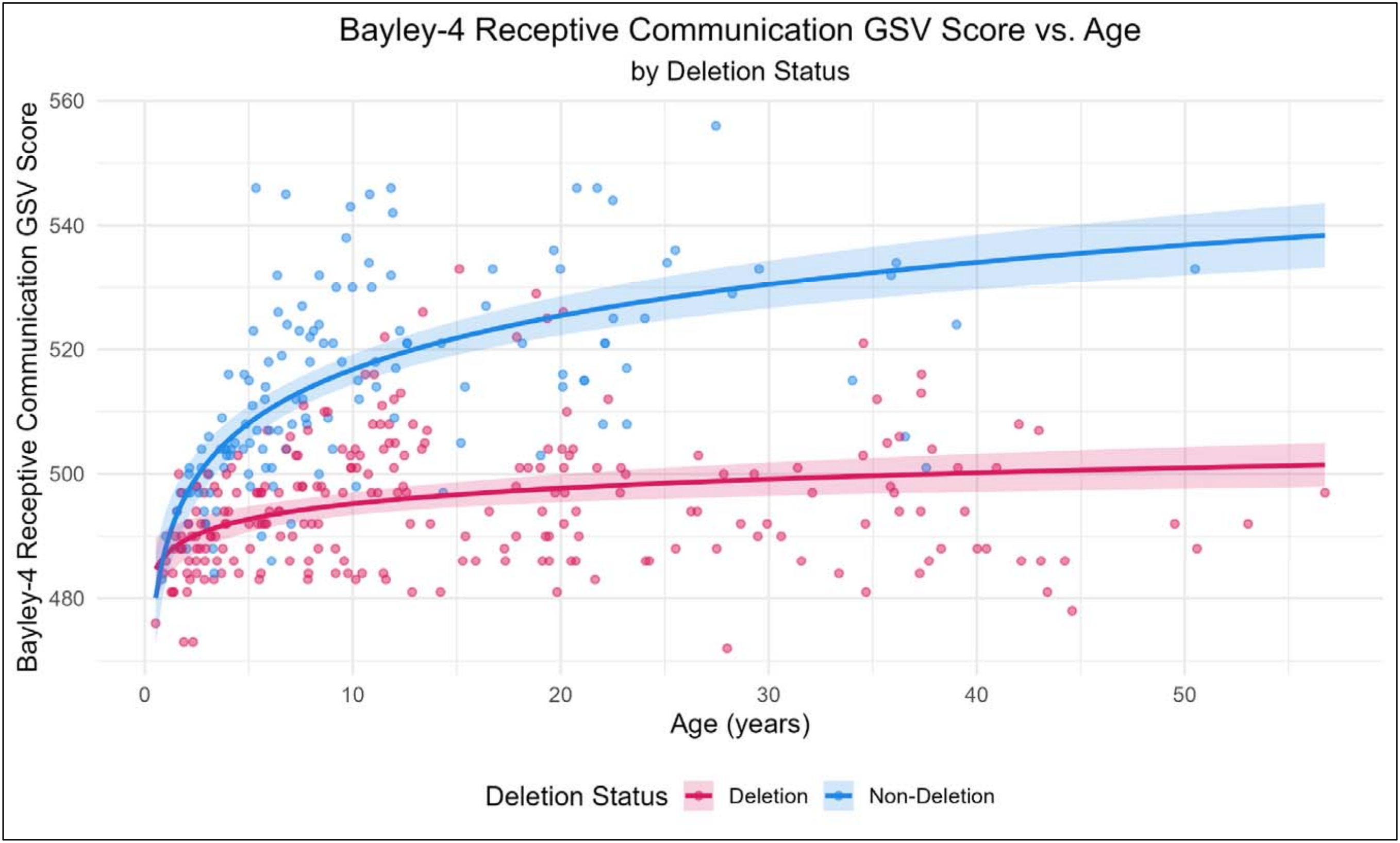
Bayley-4 Receptive Communication Growth Scale Values by Age and Deletion Status

**Figure 3.**
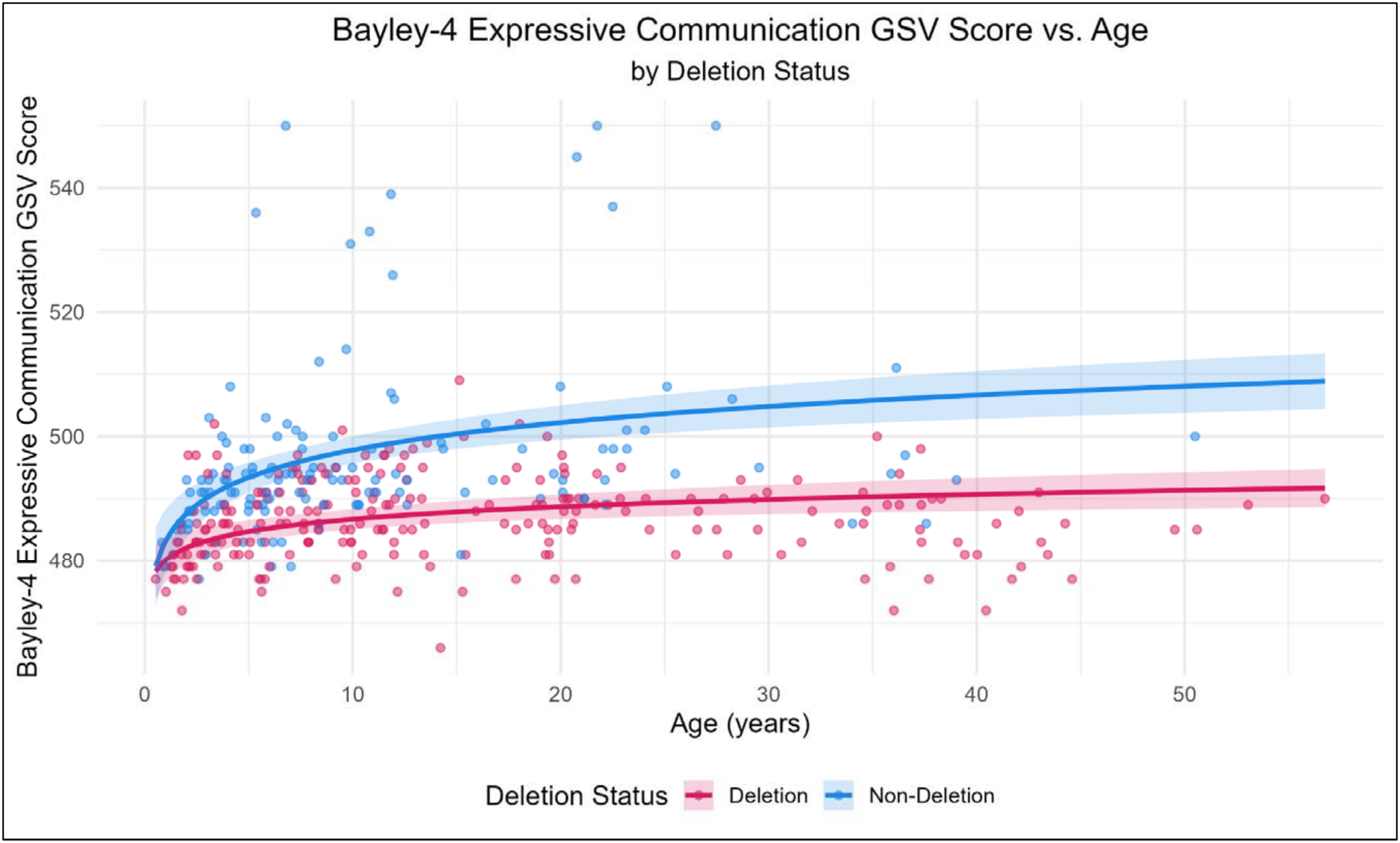
Bayley-4 Expressive Communication Growth Scale Values by Age and Deletion Status

**Figure 4.**
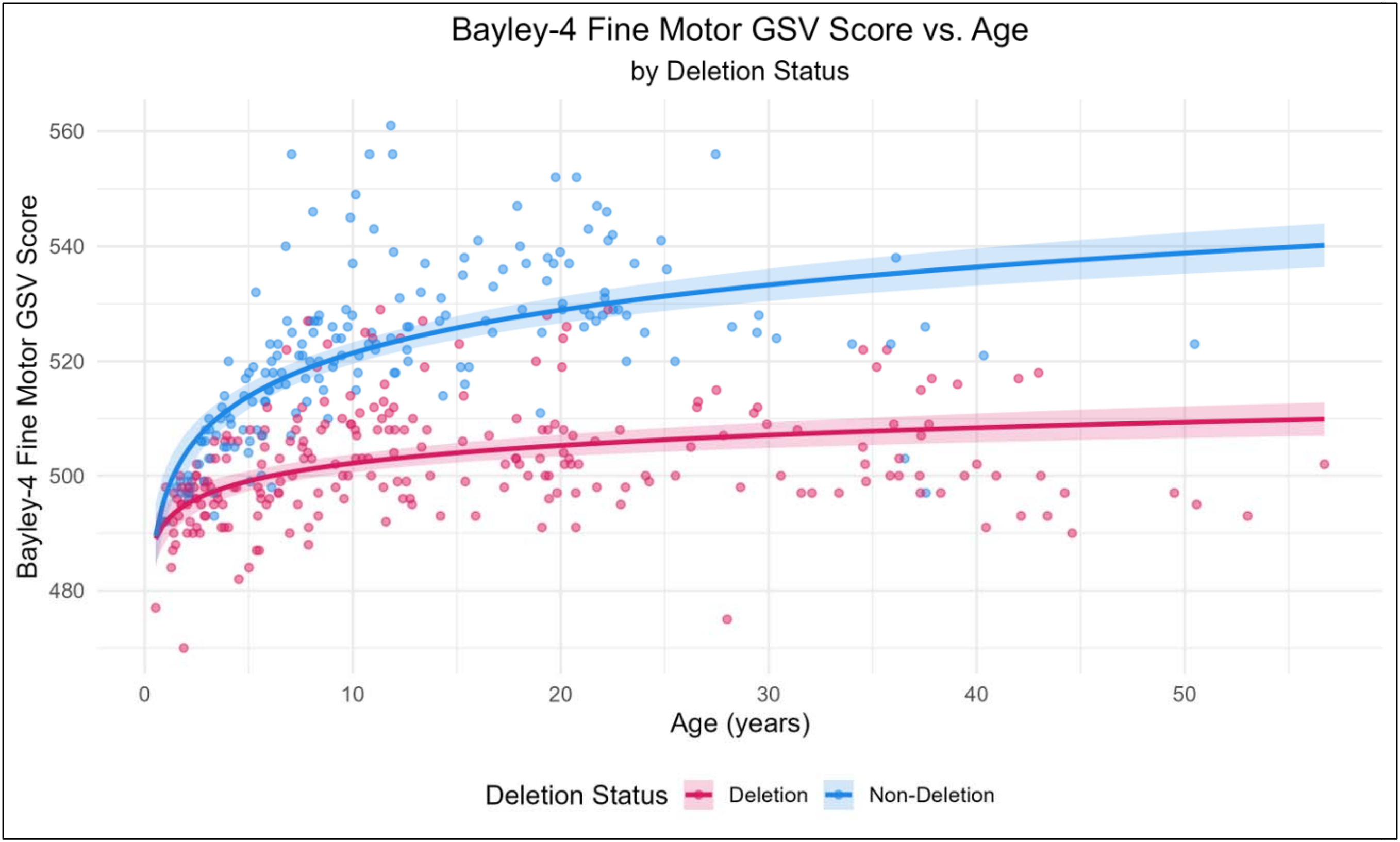
Bayley-4 Fine Motor Growth Scale Values by Age and Deletion Status

**Figure 5.**
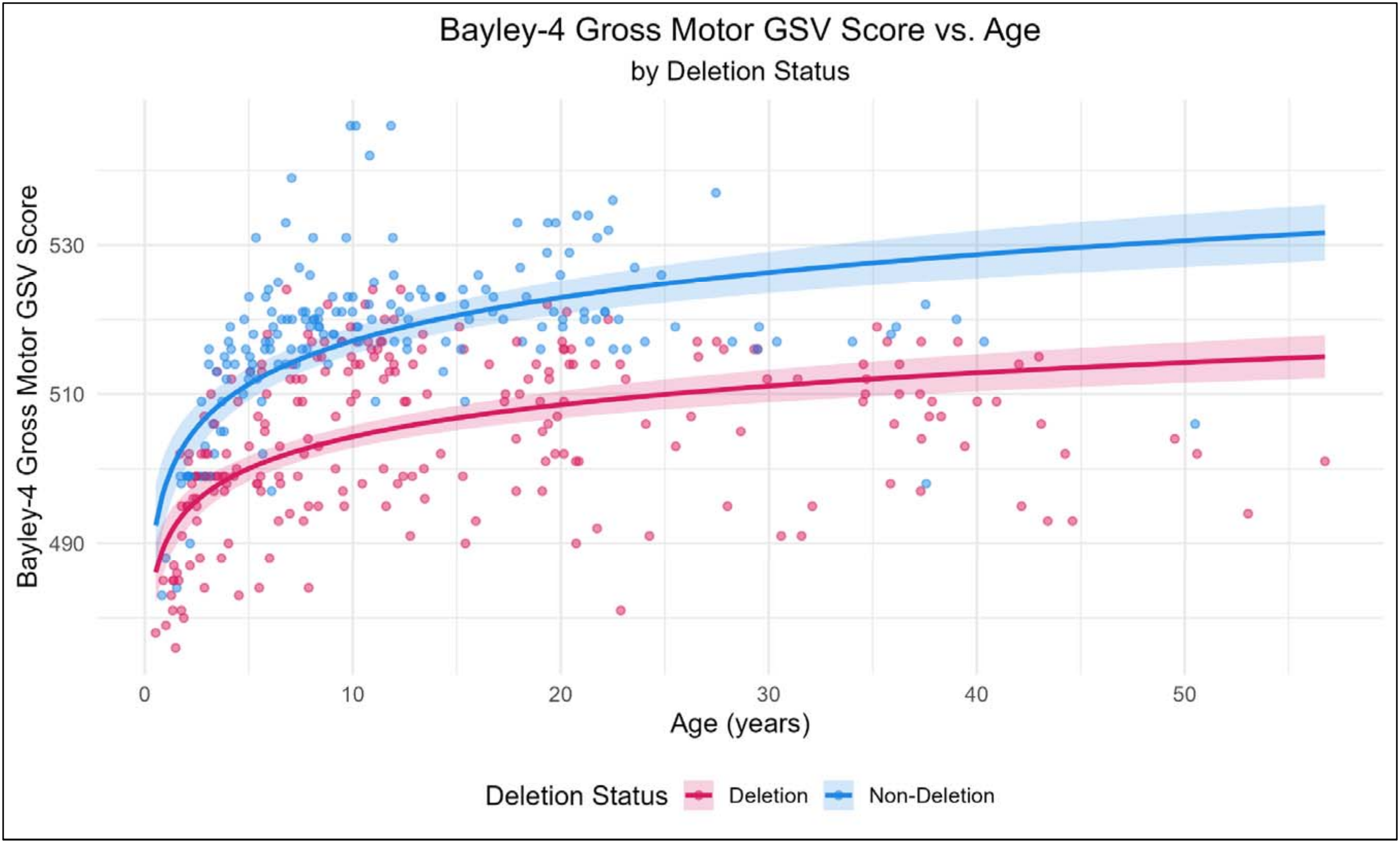
Bayley-4 Gross Motor Growth Scale Values by Age and Deletion Status

**Table 3.**
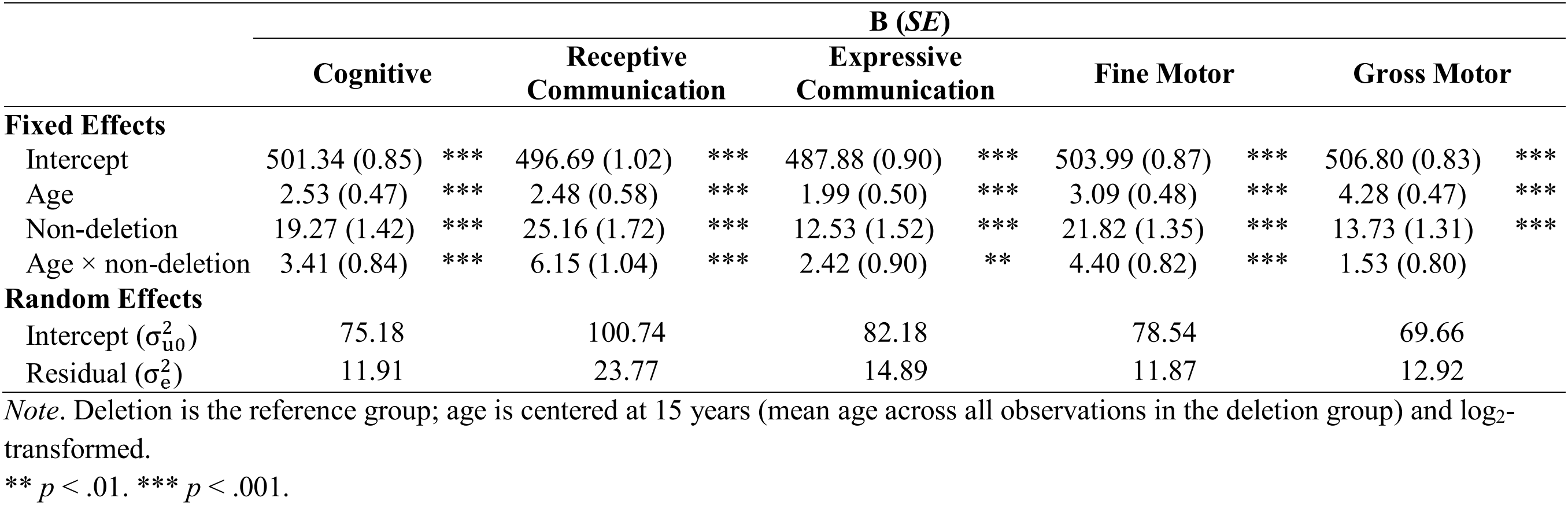
Mixed-Effects Model Estimates for Bayley-4 Growth Scale Values.

|  | **B (*SE*)** |  |  |  |  |  |  |  |  |  |
|  | **Cognitive** |  | **Receptive Communication** |  | **Expressive Communication** |  | **Fine Motor** |  | **Gross Motor** |  |
|---|---|---|---|---|---|---|---|---|---|---|
| **Fixed Effects** |  |  |  |  |  |  |  |  |  |  |
| Intercept | 501.34 (0.85) | *** | 496.69 (1.02) | *** | 487.88 (0.90) | *** | 503.99 (0.87) | *** | 506.80 (0.83) | *** |
| Age | 2.53 (0.47) | *** | 2.48 (0.58) | *** | 1.99 (0.50) | *** | 3.09 (0.48) | *** | 4.28 (0.47) | *** |
| Non-deletion | 19.27 (1.42) | *** | 25.16 (1.72) | *** | 12.53 (1.52) | *** | 21.82 (1.35) | *** | 13.73 (1.31) | *** |
| Age × non-deletion | 3.41 (0.84) | *** | 6.15 (1.04) | *** | 2.42 (0.90) | ** | 4.40 (0.82) | *** | 1.53 (0.80) |  |
| **Random Effects** |  |  |  |  |  |  |  |  |  |  |
| Intercept (σ<sup>2</sup><sub>u0</sub>) | 75.18 |  | 100.74 |  | 82.18 |  | 78.54 |  | 69.66 |  |
| Residual (σ<sup>2</sup><sub>e</sub>) | 11.91 |  | 23.77 |  | 14.89 |  | 11.87 |  | 12.92 |  |

*Note*. Deletion is the reference group; age is centered at 15 years (mean age across all observations in the deletion group) and log<sub>2</sub>-transformed.
\*\* *p* < .01. \*\*\* *p* < .001.

For Cognitive GSVs, the predicted score for the deletion group at age 15 was 501.34 (*SE* = 0.85, *p* < .001). Scores increased by 2.53 points for each doubling of age in the deletion group (*SE* = 0.47, *p* < .001), and the non-deletion group was predicted to score 19.27 points higher at age 15 (*SE* = 1.42, *p* < .001). The significant age-by-non-deletion interaction (B = 3.41, *SE* = 0.84, *p* < .001) indicated a steeper age-related increase in the non-deletion group than in the deletion group.

For Receptive Communication, the predicted deletion-group GSV at age 15 was 496.69 (*SE* = 1.02, *p* < .001), and the age coefficient was 2.48 (*SE* = 0.58, *p* < .001). The non-deletion group was predicted to score 25.16 points higher at age 15 (*SE* = 1.72, *p* < .001). The significant age-by-non-deletion interaction (B = 6.15, *SE* = 1.04, *p* < .001) indicated a steeper age-associated increase among participants with non-deletion subtypes than among participants with deletion subtypes.

For Expressive Communication, the predicted deletion-group GSV at age 15 was 487.88 (*SE* = 0.90, *p* < .001). The age coefficient was 1.99 (*SE* = 0.50, *p* < .001), and the non-deletion group was predicted to score 12.53 points higher at age 15 (*SE* = 1.52, *p* < .001). The age-by-non-deletion interaction was significant (B = 2.42, *SE* = 0.90, *p* < .01), indicating a steeper trajectory in the non-deletion group than in the deletion group.

For Fine Motor, the predicted deletion-group score at age 15 was 503.99 (*SE* = 0.87, *p* < .001), and the age coefficient was 3.09 (*SE* = 0.48, *p* < .001). The non-deletion group was predicted to score 21.82 points higher at age 15 (*SE* = 1.35, *p* < .001). The significant age-by-non-deletion interaction (B = 4.40, *SE* = 0.82, *p* < .001) indicated that the age-associated increase was steeper in the non-deletion group than in the deletion group.

For Gross Motor, the predicted deletion-group score at age 15 was 506.80 (*SE* = 0.83, *p* < .001), and the age coefficient was 4.28 (*SE* = 0.47, *p* < .001). The non-deletion group was predicted to score 13.73 points higher at age 15 (*SE* = 1.31, *p* < .001). In contrast to the other four scales, the age-by-non-deletion interaction was not statistically significant (B = 1.53, *SE* = 0.80, *p* = .057). Thus, the groups differed in predicted Gross Motor scores at age 15, but the age-related trajectories did not differ significantly under the fitted model. **Supplemental Table S5** reports model-estimated Bayley-4 GSVs by deletion status and age (1 to 25 years).

### Raw-Score Sensitivity Models

The raw-score models produced the same substantive pattern as the primary GSV models (**Table 4**). Raw scores increased with age across Cognitive (B = 4.48, *SE* = 0.86, *p* < .001), Receptive Communication (B = 1.76, *SE* = 0.48, *p* < .001), Expressive Communication (B = 1.56, *SE* = 0.43, *p* < .001), Fine Motor (B = 2.85, *SE* = 0.46, *p* < .001), and Gross Motor (B = 5.74, *SE* = 0.58, *p* < .001). At age 15, the non-deletion group had significantly higher predicted raw scores across all five scales (all *p*s < .001), with coefficients ranging from 10.46 (*SE* = 1.36) for Expressive Communication to 38.19 (*SE* = 2.64) for Cognitive. Age-by-deletion-status interactions were significant for Cognitive (B = 7.36, *SE* = 1.52, *p* < .001), Receptive Communication (B = 5.79, *SE* = 0.86, *p* < .001), Expressive Communication (B = 2.03, *SE* = 0.75, *p* < .01), and Fine Motor (B = 4.43, *SE* = 0.78, *p* < .001), but not Gross Motor (B = 1.20, *SE* = 1.00, *p* = .228). The direction and statistical significance of the age, deletion-status, and interaction effects were consistent across the GSV and raw-score models. **Supplemental Table S6** reports model-estimated Bayley-4 raw scores by deletion status and age (1 to 25 years).

**Table 4.**
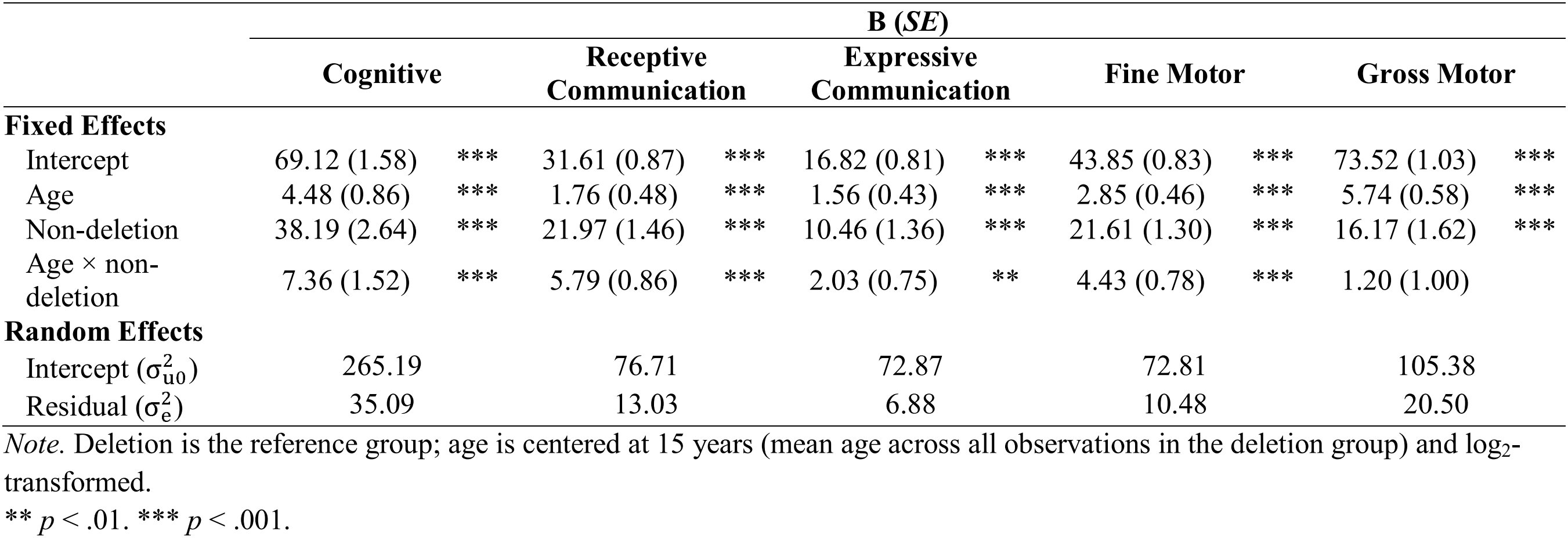
Mixed-Effects Model Estimates for Bayley-4 Raw Scores.

|  | **B (*SE*)** |  |  |  |  |  |  |  |  |  |
|  | **Cognitive** |  | **Receptive Communication** |  | **Expressive Communication** |  | **Fine Motor** |  | **Gross Motor** |  |
|---|---|---|---|---|---|---|---|---|---|---|
| **Fixed Effects** |  |  |  |  |  |  |  |  |  |  |
| Intercept | 69.12 (1.58) | *** | 31.61 (0.87) | *** | 16.82 (0.81) | *** | 43.85 (0.83) | *** | 73.52 (1.03) | *** |
| Age | 4.48 (0.86) | *** | 1.76 (0.48) | *** | 1.56 (0.43) | *** | 2.85 (0.46) | *** | 5.74 (0.58) | *** |
| Non-deletion | 38.19 (2.64) | *** | 21.97 (1.46) | *** | 10.46 (1.36) | *** | 21.61 (1.30) | *** | 16.17 (1.62) | *** |
| Age × non-deletion | 7.36 (1.52) | *** | 5.79 (0.86) | *** | 2.03 (0.75) | ** | 4.43 (0.78) | *** | 1.20 (1.00) |  |
| **Random Effects** |  |  |  |  |  |  |  |  |  |  |
| Intercept (σ<sup>2</sup><sub>u0</sub>) | 265.19 |  | 76.71 |  | 72.87 |  | 72.81 |  | 105.38 |  |
| Residual (σ<sup>2</sup><sub>e</sub>) | 35.09 |  | 13.03 |  | 6.88 |  | 10.48 |  | 20.50 |  |

*Note.* Deletion is the reference group; age is centered at 15 years (mean age across all observations in the deletion group) and log<sub>2</sub>-transformed.
\*\* *p* < .01. \*\*\* *p* < .001.

### Bayley-III Conversion Sensitivity Models

Models incorporating Bayley-III GSVs converted to the Bayley-4 metric produced the same overall pattern as the primary Bayley-4-only models. Age and non-deletion status were positively associated with Cognitive, Receptive Communication, Expressive Communication, Fine Motor, and Gross Motor GSVs (all *p*s < .001). Age-by-deletion-status interactions were significant for Cognitive, Receptive Communication, Expressive Communication, and Fine Motor (all *p*s < .001), but not Gross Motor (*p* = .062). Because the expanded models differed from the primary analyses in both score source and sample composition, coefficients were not compared directly with the Bayley-4-only estimates. Expanded sample characteristics and full model estimates are provided in the supplemental material (**Supplemental Tables S7 and S8**, respectively).

### Bayley-4 and Vineland-3 Associations

After controlling for age, baseline Bayley-4 and Vineland-3 scores were significantly and positively correlated in both molecular subtype groups (all *p*s < .001; **Tables 5 and 6**). Among deletion participants, corresponding cross-measure partial correlations were *r* = .66 for Receptive Communication, *r* = .43 for Expressive Communication, *r* = .78 for Fine Motor, and *r* = .92 for Gross Motor. Among non-deletion participants, the corresponding correlations were *r* = .62, .69, .84, and .91, respectively.

**Table 5.** Baseline Partial Correlations Between Bayley-4 and Vineland-3 Growth Scale Values, Controlling for Age, Among Participants with a Deletion Subtype.

| **Score** | 1. | 2. | 3. | 4. | 5. | 6. | 7. | 8. | 9. |
|---|---|---|---|---|---|---|---|---|---|
| 1. Bayley-4 Cognitive GSV | – | 117 | 118 | 118 | 115 | 118 | 118 | 117 | 117 |
| 2. Bayley-4 Receptive Communication GSV | .738 | – | 117 | 117 | 115 | 117 | 117 | 116 | 116 |
| 3. Bayley-4 Expressive Communication GSV | .452 | .501 | – | 118 | 115 | 118 | 118 | 117 | 117 |
| 4. Bayley-4 Fine Motor GSV | .861 | .741 | .461 | – | 115 | 118 | 118 | 117 | 117 |
| 5. Bayley-4 Gross Motor GSV | .713 | .576 | .486 | .728 | – | 115 | 115 | 115 | 115 |
| 6. Vineland-3 Receptive Communication GSV | .635 | .661 | .411 | .661 | .644 | – | 118 | 117 | 117 |
| 7. Vineland-3 Expressive Communication GSV | .397 | .459 | .428 | .430 | .413 | .691 | – | 117 | 117 |
| 8. Vineland-3 Fine Motor GSV | .775 | .617 | .433 | .784 | .769 | .686 | .428 | – | 117 |
| 9. Vineland-3 Gross Motor GSV | .640 | .525 | .435 | .645 | .923 | .627 | .403 | .741 | – |

*Note.* Pearson partial correlation coefficients controlling for chronological age in years at the Bayley-4 assessment are shown below the diagonal; pairwise sample sizes (*n*) are shown above the diagonal. Analyses used each participant’s earliest qualifying Bayley-4 and Vineland-3 assessment pair, with assessment dates no more than 8 weeks apart (*n* = 118 participants with a deletion). All correlations were significant at *p* < .001.

**Table 6.** Baseline Partial Correlations Between Bayley-4 and Vineland-3 Growth Scale Values, Controlling for Age, Among Participants with a Non-Deletion Subtype.

| **Score** | 1. | 2. | 3. | 4. | 5. | 6. | 7. | 8. | 9. |
|---|---|---|---|---|---|---|---|---|---|
| 1. Bayley-4 Cognitive GSV | – | 60 | 60 | 61 | 58 | 61 | 61 | 60 | 60 |
| 2. Bayley-4 Receptive Communication GSV | .871 | – | 60 | 60 | 57 | 60 | 60 | 60 | 60 |
| 3. Bayley-4 Expressive Communication GSV | .663 | .664 | – | 60 | 57 | 60 | 60 | 60 | 60 |
| 4. Bayley-4 Fine Motor GSV | .891 | .836 | .602 | – | 75 | 79 | 79 | 78 | 78 |
| 5. Bayley-4 Gross Motor GSV | .882 | .748 | .578 | .881 | – | 75 | 75 | 74 | 74 |
| 6. Vineland-3 Receptive Communication GSV | .741 | .622 | .567 | .690 | .772 | – | 79 | 78 | 78 |
| 7. Vineland-3 Expressive Communication GSV | .746 | .765 | .694 | .691 | .654 | .763 | – | 78 | 78 |
| 8. Vineland-3 Fine Motor GSV | .795 | .748 | .651 | .842 | .834 | .730 | .672 | – | 78 |
| 9. Vineland-3 Gross Motor GSV | .826 | .705 | .514 | .814 | .914 | .716 | .632 | .830 | – |

*Note.* Pearson partial correlation coefficients controlling for chronological age in years at the Bayley-4 assessment are shown below the diagonal; pairwise sample sizes (*n*) are shown above the diagonal. Analyses used each participant’s earliest qualifying Bayley-4 and Vineland-3 assessment pair, with assessment dates no more than 8 weeks apart (*n* = 79 participants with a non-deletion subtype). All correlations were significant at *p* < .001.

Gross Motor showed the strongest corresponding Bayley-4/Vineland-3 association in both groups, followed by Fine Motor. Communication correlations were lower than motor correlations in both groups. The Expressive Communication correlation was lower in the deletion group (*r* = .43) than in the non-deletion group (*r* = .69), whereas Receptive Communication correlations were similar across groups (*r* = .66 and .62, respectively). Across the full matrices, coefficients ranged from .40 to .92 in the deletion group and from .51 to .91 in the non-deletion group. These broad patterns indicate substantial convergence across directly-assessed developmental skills and caregiver-reported adaptive functioning, while the variation in correlation magnitude supports treating the measures as complementary rather than interchangeable.

## Discussion

In this longitudinal cohort of individuals with AS, Bayley-4 Cognitive, Receptive Communication, Expressive Communication, Fine Motor, and Gross Motor scores increased with age. The fitted log_2_-age models indicated more rapid acquisition earlier in life, followed by slower growth with increasing age. Importantly, slower growth at older ages should not be interpreted as an absence of skill acquisition within the age range represented in this study. Positive age coefficients across all five scales indicate continued developmental gains across the observed age range, including among participants whose chronological ages exceeded the normative range of the Bayley-4.

Consistent with the established AS genotype-phenotype literature, participants with non-deletion subtypes demonstrated higher levels of developmental functioning than participants with deletions (Gwaltney et al., 2024; Keute et al., 2021; Potter et al., 2026; Sadhwani et al., 2023; Yang et al., 2021). Group differences were evident in baseline descriptive statistics and in the adjusted GSV and raw-score models. At age 15, predicted scores were significantly higher in the non-deletion group than in the deletion group across all five outcomes. One plausible biological context is that typical deletion subtypes involve loss of additional genes across 15q11-q13, whereas non-deletion mechanisms primarily disrupt maternal *UBE3A* expression; however, the present analyses cannot identify the biological mechanisms underlying the observed developmental differences (Margolis et al., 2015; Yang et al., 2021). These findings extend prior research using the Bayley-III by providing edition-specific estimates for the Bayley-4 and reinforce the importance of accounting for molecular subtype when describing natural history or interpreting developmental outcomes (Sadhwani et al., 2023).

The interaction findings add nuance to the group differences in developmental levels. For Cognitive, Receptive Communication, Expressive Communication, and Fine Motor outcomes, the non-deletion group demonstrated steeper age-associated increases than the deletion group. Gross Motor differed: although the non-deletion group had higher predicted scores, the age-by-subtype interaction was not significant, suggesting similar age-related changes across groups. This distinction between group differences in level and differences in trajectory is important. A significant subtype main effect does not necessarily imply that skills change at different rates, and a nonsignificant interaction does not establish equivalent trajectories. Findings from a recent study of the Vineland-3 in individuals with AS similarly indicated nonlinear growth and lower functioning among individuals with deletion subtypes but largely parallel subtype trajectories across adaptive domains (Potter et al., 2026). The difference between the Bayley-4 and Vineland-3 findings, despite the use of identical model specifications, may reflect distinctions between skills elicited/specific parent responses gathered during standardized assessment and caregiver-reported everyday performance, although differences in sample composition and domain coverage may also contribute.

The overall pattern is broadly consistent with prior longitudinal Bayley-III research in AS, which documented continued developmental gains and lower scores among participants with deletion subtypes (Sadhwani et al., 2023). This pattern also accords with milestone findings showing that individuals with AS may acquire skills over an extended period, with the probability and timing of attainment varying by molecular subtype (Sadhwani et al., 2024). Motor milestones in that study tended to occur within a more constrained age range than some later-emerging daily living skills, which may help contextualize the absence of a statistically significant Gross Motor interaction in the present study. Another possibility is that many participants, particularly those with non-deletion subtypes, acquired a substantial proportion of the foundational Gross Motor skills represented by the Bayley-4. Limited coverage of more advanced motor skills could reduce the measure’s ability to differentiate later developmental trajectories, even in the absence of a pronounced observed score ceiling. This possibility should be evaluated through examination of item-level response patterns and the proportion of participants scoring at or near the upper end of the Gross Motor scale. Bayley-4 Gross Motor scores may also be less sensitive to later differences in gait quality, balance, posture, coordination, or movement variability. Quantitative gait research in school-age children with AS has identified clinically meaningful gait deviations even when some basic spatiotemporal features were similar to controls, although the small sample limits generalization (Narahara et al., 2025). Thus, the Gross Motor result should not be interpreted as evidence that the subtypes have equivalent motor phenotypes. Direct numerical comparison across Bayley editions is also not appropriate because the Bayley-III and Bayley-4 differ in items, scoring, normative data, and GSV construction. Nevertheless, convergence in the direction of findings across editions strengthens the broader conclusion that developmental acquisition continues over time and differs meaningfully by molecular subtype.

The score-type findings also parallel the rationale emphasized in the recent Vineland-3 AS natural history study (Potter et al., 2026). Age-equivalent scores are clinically intuitive but can mask variability because multiple raw scores correspond to the same age equivalent and because scores may be bounded at the upper end. In the Bayley-4 baseline data, 15 age-equivalent observations reached the ceiling and were recoded to 42 months, all in the non-deletion group. This compression could attenuate observed differences among higher-performing participants and limit sensitivity to within-person change. GSVs provide a more continuous, approximately equal-interval, metric specifically designed to quantify within-person growth, making them better suited than age-equivalent or raw scores for tracking change over time; the concordant raw-score sensitivity analyses further support the robustness of the observed longitudinal patterns.

The positive Bayley-4/Vineland-3 partial correlations provide evidence that developmental skills demonstrated during direct assessment correspond meaningfully with caregiver reports of everyday functioning, and because the correlations controlled for age, they are not solely attributable to shared age-related growth. The particularly strong Fine Motor and Gross Motor correlations may reflect greater overlap between tasks demonstrated in a structured assessment and motor skills observed routinely in daily life. Corresponding Expressive Communication correlations were more moderate in the deletion group (*r* = .43) than in the non-deletion group (*r* = .69), whereas Receptive Communication correlations were similar across groups (*r* = .66 and .62, respectively). Expressive Communication was the lowest domain in both subtype groups in the present study, consistent with prior Bayley-III and Vineland-II work and with findings from a recent study of the Vineland-3 in individuals with AS (Gwaltney et al., 2024; Potter et al., 2026; Sadhwani et al., 2023). This convergence across direct assessment and caregiver report reinforces expressive communication as a relative area of difficulty in AS.

However, the Vineland-3 credits functional communication across augmentative and alternative communication (AAC) modalities, whereas the Bayley-4 Expressive Communication scale primarily assesses directly demonstrated preverbal and spoken communication skills, such as vocalizations, word use, naming, and verbal responses to standardized prompts. Consequently, Bayley-4 Expressive Communication scores may not fully represent the functional expressive abilities of individuals with AS who use AAC in place of spoken communication, even though gestures, nonverbal responses, or caregiver-reported behaviors may receive credit on specific items. This difference is consistent with the characteristic communication phenotype of AS: despite minimal speech, many individuals use a diverse repertoire of gestures and other nonverbal behaviors, and some use symbolic communication (Pearson et al., 2019). Low Bayley-4 Expressive Communication scores should consequently be interpreted as evidence of substantial difficulty with the expressive skills sampled by that scale, not as a complete representation of communicative competence. More broadly, variation in the cross-measure correlations supports a multimethod approach in which direct and caregiver-reported measures provide related but noninterchangeable information.

The findings have several implications for natural history studies and clinical trials. First, age and molecular subtype should be considered when establishing expected developmental trajectories and interpreting observed change. Second, nonlinear age effects suggest that expectations for measurable change should differ across developmental stages rather than assuming a constant annual gain. Third, evidence of longitudinal growth does not by itself establish sensitivity to treatment-related change. Outcome selection should be prespecified according to the developmental stage, targeted domain, expected mechanism of benefit, and intended interpretation. Age-equivalent scores may help communicate developmental level, whereas GSVs and raw scores are generally better suited to quantifying longitudinal change; however, domain-specific psychometric performance and possible underrepresentation of later motor and multimodal communication skills should inform measure selection (Farmer et al., 2025; Farmer et al., 2023). Finally, direct assessment, caregiver report, and targeted measures of communication or motor function may provide complementary evidence across structured and everyday contexts rather than serving as substitutes for one another.

These results may also support clinical counseling, although individual predictions should be made cautiously. Group-level trajectories describe average patterns and cannot determine the amount or timing of change for a particular person. In addition, because the study did not include a comparable reference group of individuals without AS, these results cannot address how the observed trajectories differ from those of individuals without the condition. The broad age range and substantial within-group variability evident in Table 2 emphasize that individuals with the same molecular subtype may differ considerably in developmental functioning. The estimates are therefore best used to contextualize, rather than replace, individualized assessment and longitudinal observation.

Several limitations warrant consideration. Follow-up was variable, and 113 of 235 participants (48.1%) contributed a single Bayley-4 assessment (mean of 1.8 visits), so trajectory estimates reflect both within-person change and differences between individuals of different ages. Sample sizes also differed across scales, particularly for Cognitive and communication scores in the non-deletion group, because the Bayley-4 was not always appropriate and other measures were administered instead. This pattern may itself reflect true group differences in developmental functioning, and if missingness was related to unmeasured factors, some estimates could be affected. Non-deletion subtypes were combined because of limited subgroup sizes, which may obscure differences among *UBE3A* pathogenic variants, UPD, and ImpD (Sadhwani et al., 2023). GSV properties have not been formally evaluated in AS, and the log_2_(age) specification may not fully capture the shape of growth. Finally, children were more highly represented than adolescents and adults, and variation across sites and examiners may have contributed to measurement variability.

## Conclusions

Bayley-4 longitudinal data provide updated evidence of continued but nonlinear acquisition of cognitive, communication, and motor skills in individuals with AS. Participants with non-deletion subtypes demonstrated higher developmental functioning across all five scales and steeper age-related increases than participants with deletion subtypes for Cognitive, Receptive Communication, Expressive Communication, and Fine Motor outcomes. Gross Motor scores also increased with age and were higher in the non-deletion group, but the modeled age-related slopes did not differ significantly between groups. The convergence of Bayley-4 and Vineland-3 scores supports the complementary use of direct assessment and caregiver report. Together, these findings provide edition-specific natural history benchmarks and highlight the importance of molecular subtype, age, and score selection when interpreting developmental outcomes in AS. These results can inform outcome selection and expectations for change in natural history studies and clinical trials, and they offer context for clinical counseling about developmental progress in AS.

## Data Availability

The data sets used and/or analyzed during this study are available from SNP on reasonable request.

## Notes

### Competing Interest Statement

WHT and ACW have received research support and/or compensation for consulting from Ovid Therapeutics, F. Hoffman-LaRoche Ltd, and Ionis. AS has received compensation for consulting from F. Hoffman-LaRoche and Ionis. WHT has also received research support/compensation from Ultragenyx and Biogen. NA has received research support from Sanofi Genzyme, Shire Takeda, BioMarin, Amicus, and Pfizer, as well as honoraria from Sanofi Genzyme, BioMarin, Amicus, and Vitaflo. MDS has received research support from F. Hoffman-LaRoche Ltd, Biogen, and Ionis. LMB has received research support and/or compensation for consulting from Ovid Therapeutics, F. Hoffman-LaRoche Ltd, Ultragenyx, and Ionis Pharmaceuticals.

### Author Declarations

This study was approved by the Institutional Review Board at each study site: Alberta Children's Hospital, Boston Children's Hospital, BC Children's Hospital, UNC Carolina Institute for Neurodevelopmental Disabilities, Children's Hospital Colorado, Children's Hospital of Eastern Ontario, Emory University Advanced Center for Genetic Therapies, Rady Children's Hospital San Diego, Rush University Medical Center, Vanderbilt University Medical Center, Baylor College of Medicine, Cincinnati Children's Hospital, and Greenwood Genetic Center.

