## Supplementary material for "Age-Related Trajectories of Development in Angelman Syndrome as Assessed by the Bayley Scales of Infant and Toddler Development, Fourth Edition"

**Supplemental Table S1**

*Comparison of Model Metrics for Bayley-4 Receptive Communication GSV Scores*

| **Model** | **AIC** | **BIC** | **Marginal R^2^** |
| --- | --- | --- | --- |
| Spline | 2802.77 | 2830.18 | 0.177 |
| Linear | 2862.81 | 2878.48 | 0.052 |
| Quadratic | 2824.03 | 2843.61 | 0.155 |
| Log(age) | 2823.68 | 2839.35 | 0.146 |
| Log_2_(age) | 2823.68 | 2839.35 | 0.146 |
| Log_2_(age), log-transformed GSV | N/A | N/A | 0.148 |

*Note*. Candidate models were estimated using maximum likelihood, with Receptive Communication growth scale values (GSVs) as the outcome. AIC and BIC values for the model with the log-transformed GSV outcome are not directly comparable with those from models using GSVs on the original scale. Final models were estimated using restricted maximum likelihood.

**Supplemental Table S2**

*Number (%) of Participants by Number of Observations and Molecular Subtype*

|  | *n* (%) | | |
| --- | --- | --- | --- |
| **Number of Observations** | **Deletion (*n* = 139)** | **Non-deletion**  **(*n* = 96)** | **Total (*N* = 235)** |
| Participants with one observation | 71 (51.1%) | 42 (43.8%) | 113 (48.1%) |
| Participants with two or more observations | 38 (48.9%) | 54 (56.3%) | 122 (51.9%) |

*Note*. Percentages use the total number of unique participants in each subtype column as the denominator.

**Supplemental Table S3**

*Number (%) of Participants by Age Band and Molecular Subtype*

|  | ***n* (%)** | | |
| --- | --- | --- | --- |
| **Age Band (years)** | **Deletion (*n* = 139)** | **Non-deletion**  **(*n* = 96)** | **Total (N = 235)** |
| 0-3 | 37 (26.6%) | 19 (19.8%) | 56 (23.8%) |
| 4-6 | 23 (16.5%) | 25 (26.0%) | 48 (20.4%) |
| 7-12 | 39 (28.1%) | 33 (34.4%) | 72 (30.6%) |
| 13-17 | 16 (11.5%) | 12 (12.5%) | 28 (11.9%) |
| 18-30 | 25 (18.0%) | 22 (22.9%) | 47 (20.0%) |
| 31+ | 19 (13.7%) | 7 (7.3%) | 26 (11.1%) |

*Note*. Percentages use the number of unique participants in each subtype column as the denominator. Participants with observations in more than one age band are counted in each band they appear in, so column percentages may sum to more than 100%.

**Supplemental Table S4**

*Number (%) of Observations by Age Band and Molecular Subtype*

|  | ***n* (%)** | | |
| --- | --- | --- | --- |
| **Age Band (years)** | **Deletion (*n* = 239)** | **Non-deletion**  **(*n* = 181)** | **Total (N = 420)** |
| 0-3 | 51 (21.3%) | 29 (16.0%) | 80 (19.0%) |
| 4-6 | 28 (11.7%) | 33 (18.2%) | 61 (14.5%) |
| 7-12 | 59 (24.7%) | 53 (29.3%) | 112 (26.7%) |
| 13-17 | 18 (7.5%) | 17 (9.4%) | 35 (8.3%) |
| 18-30 | 45 (18.8%) | 40 (22.1%) | 85 (20.2%) |
| 31+ | 38 (15.9%) | 9 (5.0%) | 47 (11.2%) |

*Note*. Percentages use the total number of observations in each subtype column as the denominator.

**Supplemental Table S5**

*Model-Estimated Bayley-4 Growth Scale Values by Age and Deletion Status*

|  | **Cognitive** | | **Receptive Communication** | | **Expressive Communication** | | **Fine Motor** | | **Gross Motor** | |
| --- | --- | --- | --- | --- | --- | --- | --- | --- | --- | --- |
| **Age (years)** | **Deletion** | **Non-deletion** | **Deletion** | **Non-deletion** | **Deletion** | **Non-deletion** | **Deletion** | **Non-deletion** | **Deletion** | **Non-deletion** |
| 1 | 491.46 | 497.40 | 487.00 | 488.13 | 480.11 | 483.18 | 491.92 | 496.55 | 490.08 | 497.83 |
| 2 | 493.99 | 503.34 | 489.48 | 496.76 | 482.10 | 487.59 | 495.01 | 504.04 | 494.36 | 503.64 |
| 3 | 495.47 | 506.82 | 490.93 | 501.81 | 483.26 | 490.17 | 496.82 | 508.42 | 496.86 | 507.04 |
| 4 | 496.52 | 509.28 | 491.96 | 505.39 | 484.09 | 492.00 | 498.10 | 511.53 | 498.64 | 509.45 |
| 5 | 497.33 | 511.20 | 492.76 | 508.17 | 484.73 | 493.42 | 499.09 | 513.94 | 500.02 | 511.32 |
| 6 | 498.00 | 512.76 | 493.41 | 510.44 | 485.25 | 494.58 | 499.91 | 515.91 | 501.14 | 512.85 |
| 7 | 498.56 | 514.08 | 493.96 | 512.36 | 485.69 | 495.56 | 500.59 | 517.57 | 502.09 | 514.14 |
| 8 | 499.05 | 515.22 | 494.44 | 514.02 | 486.08 | 496.41 | 501.19 | 519.02 | 502.92 | 515.26 |
| 9 | 499.48 | 516.23 | 494.86 | 515.49 | 486.41 | 497.16 | 501.71 | 520.29 | 503.65 | 516.25 |
| 10 | 499.86 | 517.14 | 495.24 | 516.80 | 486.72 | 497.83 | 502.18 | 521.43 | 504.30 | 517.13 |
| 11 | 500.21 | 517.95 | 495.58 | 517.99 | 486.99 | 498.44 | 502.61 | 522.46 | 504.88 | 517.93 |
| 12 | 500.53 | 518.70 | 495.89 | 519.07 | 487.24 | 498.99 | 503.00 | 523.40 | 505.42 | 518.66 |
| 13 | 500.82 | 519.38 | 496.18 | 520.07 | 487.47 | 499.50 | 503.35 | 524.26 | 505.92 | 519.33 |
| 14 | 501.09 | 520.02 | 496.44 | 520.99 | 487.68 | 499.97 | 503.68 | 525.06 | 506.37 | 519.95 |
| 15 | 501.34 | 520.61 | 496.69 | 521.85 | 487.88 | 500.41 | 503.99 | 525.81 | 506.80 | 520.53 |
| 16 | 501.58 | 521.16 | 496.92 | 522.65 | 488.07 | 500.82 | 504.28 | 526.51 | 507.20 | 521.07 |
| 17 | 501.80 | 521.68 | 497.14 | 523.41 | 488.24 | 501.21 | 504.55 | 527.16 | 507.57 | 521.58 |
| 18 | 502.01 | 522.17 | 497.34 | 524.12 | 488.40 | 501.57 | 504.80 | 527.78 | 507.93 | 522.06 |
| 19 | 502.20 | 522.64 | 497.54 | 524.79 | 488.56 | 501.91 | 505.04 | 528.36 | 508.26 | 522.51 |
| 20 | 502.39 | 523.08 | 497.72 | 525.43 | 488.71 | 502.24 | 505.27 | 528.92 | 508.58 | 522.94 |
| 21 | 502.57 | 523.49 | 497.89 | 526.04 | 488.85 | 502.55 | 505.49 | 529.45 | 508.88 | 523.35 |
| 22 | 502.74 | 523.89 | 498.06 | 526.62 | 488.98 | 502.85 | 505.70 | 529.95 | 509.16 | 523.74 |
| 23 | 502.90 | 524.27 | 498.22 | 527.17 | 489.11 | 503.13 | 505.90 | 530.43 | 509.44 | 524.11 |
| 24 | 503.06 | 524.64 | 498.37 | 527.70 | 489.23 | 503.40 | 506.09 | 530.89 | 509.70 | 524.47 |
| 25 | 503.20 | 524.99 | 498.52 | 528.21 | 489.35 | 503.66 | 506.27 | 531.33 | 509.95 | 524.81 |

*Note*. Estimated growth scale values were calculated from the fixed-effects estimates of each mixed-effects model (Table 3): intercept + (β_age_ × log_2_[age/15]) for the deletion group, with the non-deletion main effect and age × non-deletion interaction added for the non-deletion group. Deletion is the reference group; age is centered at 15 years (mean age in the deletion group) and log_2_-transformed.

**Supplemental Table S6**

*Model-Estimated Bayley-4 Raw Scores by Age and Deletion Status*

|  | **Cognitive** | | **Receptive Communication** | | **Expressive Communication** | | **Fine Motor** | | **Gross Motor** | |
| --- | --- | --- | --- | --- | --- | --- | --- | --- | --- | --- |
| **Age (years)** | **Deletion** | **Non-deletion** | **Deletion** | **Non-deletion** | **Deletion** | **Non-deletion** | **Deletion** | **Non-deletion** | **Deletion** | **Non-deletion** |
| 1 | 51.62 | 61.05 | 24.73 | 24.08 | 10.73 | 13.25 | 32.72 | 37.02 | 51.09 | 62.58 |
| 2 | 56.10 | 72.89 | 26.49 | 31.63 | 12.29 | 16.84 | 35.57 | 44.30 | 56.83 | 69.52 |
| 3 | 58.72 | 79.82 | 27.52 | 36.05 | 13.20 | 18.94 | 37.23 | 48.56 | 60.19 | 73.58 |
| 4 | 60.58 | 84.73 | 28.25 | 39.18 | 13.85 | 20.43 | 38.42 | 51.58 | 62.57 | 76.46 |
| 5 | 62.02 | 88.54 | 28.82 | 41.61 | 14.35 | 21.59 | 39.33 | 53.92 | 64.42 | 78.69 |
| 6 | 63.20 | 91.66 | 29.28 | 43.60 | 14.76 | 22.53 | 40.08 | 55.84 | 65.93 | 80.52 |
| 7 | 64.19 | 94.29 | 29.67 | 45.28 | 15.10 | 23.33 | 40.72 | 57.46 | 67.21 | 82.06 |
| 8 | 65.06 | 96.57 | 30.01 | 46.73 | 15.41 | 24.02 | 41.27 | 58.86 | 68.31 | 83.40 |
| 9 | 65.82 | 98.58 | 30.31 | 48.02 | 15.67 | 24.63 | 41.75 | 60.09 | 69.29 | 84.58 |
| 10 | 66.50 | 100.38 | 30.58 | 49.16 | 15.91 | 25.18 | 42.18 | 61.20 | 70.16 | 85.63 |
| 11 | 67.12 | 102.01 | 30.82 | 50.20 | 16.12 | 25.67 | 42.57 | 62.20 | 70.95 | 86.58 |
| 12 | 67.68 | 103.50 | 31.04 | 51.15 | 16.32 | 26.12 | 42.93 | 63.12 | 71.67 | 87.46 |
| 13 | 68.20 | 104.87 | 31.25 | 52.02 | 16.50 | 26.54 | 43.26 | 63.96 | 72.33 | 88.26 |
| 14 | 68.67 | 106.13 | 31.43 | 52.83 | 16.66 | 26.92 | 43.57 | 64.74 | 72.95 | 89.00 |
| 15 | 69.12 | 107.31 | 31.61 | 53.58 | 16.82 | 27.28 | 43.85 | 65.46 | 73.52 | 89.69 |
| 16 | 69.54 | 108.41 | 31.77 | 54.28 | 16.97 | 27.61 | 44.12 | 66.14 | 74.05 | 90.34 |
| 17 | 69.93 | 109.45 | 31.93 | 54.94 | 17.10 | 27.93 | 44.36 | 66.77 | 74.56 | 90.94 |
| 18 | 70.30 | 110.42 | 32.07 | 55.57 | 17.23 | 28.22 | 44.60 | 67.37 | 75.03 | 91.52 |
| 19 | 70.65 | 111.35 | 32.21 | 56.15 | 17.35 | 28.50 | 44.82 | 67.94 | 75.48 | 92.06 |
| 20 | 70.98 | 112.22 | 32.34 | 56.71 | 17.47 | 28.77 | 45.03 | 68.48 | 75.90 | 92.57 |
| 21 | 71.29 | 113.06 | 32.46 | 57.24 | 17.58 | 29.02 | 45.23 | 68.99 | 76.31 | 93.06 |
| 22 | 71.60 | 113.85 | 32.58 | 57.75 | 17.68 | 29.26 | 45.42 | 69.48 | 76.69 | 93.52 |
| 23 | 71.88 | 114.61 | 32.70 | 58.24 | 17.78 | 29.49 | 45.61 | 69.95 | 77.06 | 93.97 |
| 24 | 72.16 | 115.34 | 32.80 | 58.70 | 17.88 | 29.71 | 45.78 | 70.40 | 77.41 | 94.40 |
| 25 | 72.42 | 116.04 | 32.91 | 59.14 | 17.97 | 29.93 | 45.95 | 70.83 | 77.75 | 94.80 |

*Note*. Estimated raw scores were calculated from the fixed-effects estimates of each mixed-effects model (Table 4): intercept + (β_age_ × log_2_[age/15]) for the deletion group, with the non-deletion main effect and age × non-deletion interaction added for the non-deletion group. Deletion is the reference group; age is centered at 15 years (mean age in the deletion group) and log_2_-transformed.

**Supplemental Table S7**

*Participant Characteristics (Bayley-III and Bayley-4)*

| **Variable** | **Deletion**  **(*n* = 330)** | **Non-deletion**  **(*n* = 167)** | **Overall**  **(*N* = 497)** |
| --- | --- | --- | --- |
| **Sex, *n* (%)** |  |  |  |
| Male | 154 (47%) | 96 (57%) | 250 (50%) |
| Female | 176 (53%) | 71 (43%) | 247 (50%) |
| **Race, *n* (%)** |  |  |  |
| White | 249 (75%) | 142 (85%) | 391 (78%) |
| Black | 16 (4%) | 3 (1%) | 19 (3%) |
| Asian | 19 (5%) | 4 (2%) | 23 (4%) |
| Other | 7 (2%) | 2 (1%) | 9 (1%) |
| Multiracial | 35 (10%) | 15 (8%) | 50 (10%) |
| Unknown/Missing | 4 (1%) | 1 (0%) | 5 (1%) |
| **Ethnicity (Hispanic/Latino), *n* (%)** |  |  |  |
| Yes | 67 (20%) | 17 (10%) | 84 (16%) |
| No | 258 (78%) | 147 (88%) | 405 (81%) |
| Unknown | 5 (1%) | 3 (1%) | 8 (1%) |
| **Age at Baseline (Years)** |  |  |  |
| Mean (*SD*) | 8.1 (9.2) | 8.5 (8.1) | 8.2 (8.9) |
| Range | 0.5-56.7 | 0.4-50.5 | 0.4-56.7 |
| **Age at Final Visit (Years)** |  |  |  |
| Mean (*SD*) | 10.8 (9.8) | 11.4 (8.6) | 11.0 (9.4) |
| Range | 0.5-56.7 | 1.0-50.5 | 0.5-56.7 |
| **Number of Visits** |  |  |  |
| Mean (*SD*) | 2.8 (2.0) | 2.7 (1.9) | 2.7 (2.0) |
| Range | 1-11 | 1-8 | 1-11 |

*Note*. The expanded sample used in the Bayley-III conversion sensitivity analyses included participants from three additional sites not represented in the primary Bayley-4 sample: Baylor College of Medicine, Cincinnati Children's Hospital, and Greenwood Genetic Center. Continuous variables were evaluated using Wilcoxon rank-sum tests; sex was evaluated using a chi-square test; and race and ethnicity were evaluated using Fisher’s exact tests because some cell counts were <5. P-values were Bonferroni-adjusted for six comparisons. Only baseline age differed significantly between groups (adjusted *p* = .026).

**Supplemental Table S8**

*Mixed-Effects Model Estimates for Converted Bayley-III and Bayley-4 Growth Scale Values*

|  | **β (*SE*)** | | | | | | | | | |
| --- | --- | --- | --- | --- | --- | --- | --- | --- | --- | --- |
|  | **Cognitive** | | **Receptive Communication** | | **Expressive Communication** | | **Fine Motor** | | **Gross Motor** | |
| **Fixed Effects** |  | | | | | | | | | |
| Intercept | 504.84 (0.50) | *** | 497.61 (0.62) | *** | 487.49 (0.49) | *** | 503.99 (0.87) | *** | 507.64 (0.50) | *** |
| Age | 3.53 (0.24) | *** | 3.57 (0.33) | *** | 1.25 (0.26) | *** | 3.09 (0.48) | *** | 5.77 (0.25) | *** |
| Non-deletion | 16.28 (0.87) | *** | 22.79 (1.09) | *** | 12.45 (0.86) | *** | 21.82 (1.35) | *** | 11.24 (0.85) | *** |
| Age × non-deletion | 3.14 (0.48) | *** | 5.26 (0.65) | *** | 2.61 (0.51) | *** | 4.40 (0.82) | *** | -0.84 (0.45) |  |
| **Random Effects** |  | | | | | | | | | |
| Intercept ($\sigma_{u0}^{2}$) | 61.22 | | 85.97 | | 54.37 | | 78.54 | | 60.78 | |
| Residual ($\sigma_{e}^{2}$) | 21.42 | | 43.95 | | 26.99 | | 11.87 | | 23.23 | |

*Note*. Deletion is the reference group; age is centered at 10 years (mean of the deletion group) and log_2_-transformed.

** *p* < .01. *** *p* < .001.
